# Gut microbiota diversity and community structure associated with intestinal parasitic infections in school-age children in the Ahanta West municipality, Ghana

**DOI:** 10.64898/2026.12.07.26369896

**Authors:** Esther Boakye Agyemang, Moses Etsey, Elizabeth Wiafe, Susana Makafui Abla Yeboah, Daniel Ofori Amanfo, Kurtroger Asare Boahen Okyere, Rosemond Enam Mawuenyega, Emmanuel Kobla Atsu Amewu, Kwadwo Boampong, Alexander Kwarteng, Amma Aboagyewa Larbi

**Author notes:** **Corresponding Author:** (ME). These authors contributed equally to this work (Esther Boakye Agyemang, Emmanuel Kobla Atsu Amewu, Alexander Kwarteng, Amma Aboagyewa Larbi). These authors also contributed equally to this work (Elizabeth Wiafe, Susana Makafui Abla Yeboah, Daniel Ofori Amanfo, Kurtroger Asare Boahen Okyere, Rosemond Enam Mawuenyega, Kwadwo Boampong).

## Abstract

Intestinal parasites and the gut microbiota coexist within the gastrointestinal tract and may interact through host immune responses, nutrient availability, mucosal function and microbial metabolism. This study examined how gut microbial diversity and community structure is associated to intestinal parasitic infection status and intensity. Stool samples were examined using the wet mount technique. Then, 16S rRNA gene sequencing was performed on 43 parasite-positive and 33 parasite-negative samples. Six additional parasite-negative children recruited outside of the study population were included as an exploratory healthy-control group. The V4 region of the bacterial 16S rRNA gene was sequenced and processed. Alpha-diversity and beta-diversity were assessed using various metrics, combined with principal coordinates analysis, and differential-abundance testing with false-discovery-rate correction. The predominant intestinal parasite was *Ascaris spp*., and the gut microbiota was dominated by the phyla Bacteroidota and Bacillota, with *Segatella* as the most abundant genus. Parasite-positive participants had a higher descriptive median richness than parasite-negative participants (353 versus 309 observed ASVs), but this difference was not statistically significant (Mann-Whitney p = 0.2922). No phylum or genus was significantly differentially abundant between parasite-positive and parasite-negative participants after FDR correction. PERMANOVA detected no overall community-composition difference between parasite-positive and parasite-negative participants; however, PERMDISP indicated differences in dispersion for Bray-Curtis (FDR q = 0.039) and weighted UniFrac (q = 0.0327). Alpha diversity and PERMANOVA did not differ significantly across infection-intensity groups, although unweighted UniFrac PERMDISP indicated unequal dispersion (BH-adjusted q = 0.0474). PERMANOVA comparisons found differences between the external controls and both study groups (adjusted q ≤ 0.0006), but these differences cannot be attributed specifically to infection because the controls were recruited outside the study population. These findings indicate that intestinal parasitism was not associated with a detectable whole-community shift in this population, while emphasizing the importance of using an appropriately matched internal control.

## Introduction

The gastrointestinal tract (GIT) contains a complex microbial ecosystem that contributes to digestion, nutrient metabolism, maintenance of intestinal barrier function and regulation of host immune responses. The composition of this microbial community is influenced by multiple factors, including age, diet, geography, lifestyle, medication exposure and health status [1,2]. Disturbances in the microbial community, commonly referred to as dysbiosis, may reflect a combined influence of host characteristics, environmental exposures and disease conditions.

Intestinal parasites occupy the same gastrointestinal environment and therefore have the potential to interact directly or indirectly with resident microorganisms. Intestinal parasitic infection (IPI) has become an important biological factor that is capable of shaping the composition of the gut microbiota, especially in children whose microbial communities are undergoing maturation. The GIT provides an ecological niche where the host, resident gut microbiota and intestinal parasites co-exist and mutually and dynamically interact in a complex bidirectional relationship [3,4]. Increasing evidence suggests that IPI may not occur in isolation but rather may influence and be influenced by the gut microbial communities. This bidirectional interaction involves a complex host-microbe-parasite interaction that can affect infection susceptibility, immune responses, parasite survival, colonization success, disease severity and intestinal homeostasis [3–5].

Since the parasite and the gut microorganisms cohabitate in the same intestinal environment, they interact directly through competition for nutrients and ecological space, and indirectly through modulation of host physiological and host immune processes [3,6,7]. These interactions may be associated with alterations and disturbances in the diversity and relative abundance of microbial communities, as well as metabolic activity, although the nature and extent of these changes vary across parasite species and host populations [3,8,9]. These alterations in the diversity and abundance of the microbial communities are termed as dysbiosis. Additionally, these interactions may lead to parasite-induced intestinal inflammation, tissue damage and epithelial disruption that may create favourable conditions for the opportunistic microbial expansion or dysbiosis. Moreover, the state of the gut microbiota could also influence the host’s susceptibility to future infection [10,11].

Studies investigating parasite-gut microbiota in human population have reported varying findings. In some studies, Blastocystis was associated with significantly higher bacterial diversity and consistently linked to a healthy gut microbiota composition characterized by a higher abundance of Clostridia and butyrate-producing genera, like Faecalibacterium and Roseburia, along with a reduction in potentially proinflammatory Enterobacteriaceae [11–13]. Similarly, one study reported non-pathogenic Entamoeba species been strongly correlated with increased bacterial diversity and compositional shift in the gut microbiome that inversely correlate with autoimmune and inflammatory disorders [13]. However, infection with E. histolytica in children have been linked to expansion of Prevotella copri, a taxon associated with gut inflammation and environmental enteric dysfunction (EED) [14,15]. Berry et al., [16] reported Giardia infection in children to be associated with a consistent increase in Prevotella and a reduction in Gammaproteobacteria, especially Escherichia, a gut microbiota profile that may offer protection against severe diarrhoea. In other studies, Giardia duodenalis and Cryptosporidium spp. were associated with pathogenic dysbiosis in the gut [17,18].

Helminths may also influence the intestinal environment through modulation of host immune responses, changes in mucosal and mucus function and competition for nutrients, while the microbiota may in turn affect parasite establishment and persistence. Helminth colonized children have been found to harbour more diverse gut microbial communities and increase alpha diversities than their uninfected peers in some studies [8,9]. Studies involving children in Malaysia, Gabon and Zimbabwe reported greater species richness linked to Trichuris, Ascaris and hookworm infections [4,19]. However, research in Ecuadorian children reported that Trichuris and Ascaris co-infection was associated with a reduction in the abundance of certain beneficial bacteria and a reduction in overall diversity of microbiota [20,21].

These variations in the changes in the microbiota induced by intestinal parasites show that their effect on gut microbiota diversity is inconsistent and context-dependent.

Despite previous research examining associations between the IPIs and the composition, richness and diversity of the gut microbial communities, several limitations remain relevant. First, the differences in study populations, geographical settings, nutritional and environmental exposures and parasite species limit direct comparisons between studies. Host characteristics and previous treatments may also influence the gut microbiota and complicate the attribution of observed microbial differences to parasitic infection alone. In addition, though comparison of gut microbiota between infected and non-infected children has been undertaken, the relationship between infection intensity and gut microbiota composition remains an important focus area that requires investigation. Evidence is needed to establish whether differences in microbial community structure are associated with just infection status or whether microbial composition of the gut varies according to infection intensity among infected children. Also, there is limited directly comparable evidence on IPIs and associated gut microbiota characteristics among school-age children in rural Ghanaian communities.

This study determined whether gut microbial richness, diversity, community composition or taxonomic abundance differed between parasite-positive and parasite-negative children.

## Materials and Methods

### Study design and population

A cross-sectional study recruited children through community health screening from selected communities in the Ahanta West Municipality of the Western Region of Ghana between December 4, 2022 and December 30, 2022. School-age children with chronic gastrointestinal disease were excluded from the study. The cohort comprised 43 parasite-positive children and 33 parasite-negative children, yielding a primary cohort of 76 participants. Six parasite-negative children recruited in the Oforikrom Municipal, outside the study population, were included as an exploratory healthy-control group.

### Participant characteristics

Demographic, medical, and anthropometric data were collected for all participants in the primary cohort. Age and sex were recorded at enrollment, and medical history was obtained to document recent antibiotic and anthelminthic drug use. Anthropometric measurements, including height and weight, were taken to assess nutritional status and linear growth.

### Parasitological examination and classification

Fresh stool samples were collected from the participants, homogenized with saline water and examined microscopically using the wet mount technique. Intestinal parasites were identified on the basis of the morphology eggs, larvae, cyst or other parasitic forms. Participants were classified as parasite-positive or parasite-negative based on detection of parasite in the stool.

The parasite-positive participants were further classified according to parasite burden using a semi-quantitative microscopic estimate of eggs or cysts in stool preparations. A grade of +, indicating one to two eggs or cysts per field or only a few in the entire smear, represented very low intensity; ++, several per field, represented low intensity; +++, numerous eggs or cysts in most fields, represented moderate intensity; and ++++, fields crowded with eggs or cysts, represented high intensity.

### DNA extraction

Stool samples were collected in sterile containers prefilled with RNAlater and preserved at −20°C until processing. Genomic DNA was extracted from 400µL of stool using the QIAamp DNA Stool Mini Kit (Qiagen, Germany), following the manufacturer’s protocol. DNA yield and purity were assessed using a NanoDrop spectrophotometer and Qubit 3.0 fluorometer. Extraction blanks were included as negative controls. The extracted DNA was eluted in 50µL of DNA elution buffer and stored at −20°C until sequencing.

### PCR amplification and sequencing

The V4 region of the bacterial 16S rRNA gene was amplified using barcoded 515F and 806R primers. PCR amplification was performed for 35 cycles, after which the amplicons were quantified and assessed for size. Equal amounts of amplicons were pooled, purified and subjected to reconditioning PCR to obtain the final 16S rRNA V4 amplicon library. The final library was adjusted to 10 pM and sequenced on an Illumina MiSeq using the MiSeq Reagent Kit v3 with 2 × 270-bp paired-end reads and a 12-cycle index read. PhiX was spiked into the run at about 15-30% to improve sequence diversity.

### Bioinformatics and statistical analysis

#### Taxonomic classification

Raw 2 × 270-bp paired-end reads were processed using the DADA2 pipeline. Forward reads were truncated to 220 bp and reverse reads to 160 bp. Low-quality reads and PhiX reads were removed. Reads were filtered with maxN = 0, maxEE = c(2, 2) and truncQ = 2. Error-rate learning, dereplication, denoising, paired-read merging and chimeric-sequence removal were performed using DADA2. Amplicon sequence variants (ASVs) were classified against the SILVA 138.2 reference database using the genus and species training sets. The resulting ASV count table, taxonomy table and sample metadata were combined into a phyloseq object. Extraction blanks (n = 3) were sequenced alongside biological samples to identify reagent contaminants. Technical controls were excluded from biological analyses because their low read counts would have reduced the rarefaction depth from 37,120 to 461 reads, discarding nearly all samples.

#### Diversity and statistical analysis

Alpha diversity was quantified using observed ASVs, Chao1, Shannon diversity, Simpson dominance, Gini-Simpson diversity, inverse Simpson and Pielou evenness. Diversity was calculated from raw counts and counts rarefied without replacement to the minimum sample depth of 37,120 reads using a fixed seed of 42. Mann-Whitney U tests were used for two-group comparisons, and Kruskal-Wallis tests were used for comparisons involving three or more groups. A minimum group size of three was required for categorical analyses.

Beta diversity was assessed using Bray-Curtis dissimilarity and weighted and unweighted UniFrac distances. A midpoint-rooted phylogenetic tree was used for UniFrac calculations. Principal coordinate analysis was used for ordination, with 95% confidence ellipses for groups containing at least three samples. PERMANOVA and PERMDISP were applied to overall and pairwise group comparisons using 9,999 permutations. Benjamini-Hochberg correction was applied to pairwise PERMANOVA and PERMDISP p-values. Within parasite-positive participants, age and BMI-for-age Z-score were evaluated using Spearman correlations. Age and BMI-for-age Z-score were also divided into tertiles calculated within the parasite-positive cohort for discrete beta-diversity analyses.

#### Differential abundance and relative abundance

ASV counts were collapsed to phylum and genus levels and expressed as relative abundance percentages. Differential abundance was assessed using two-sided Mann-Whitney U tests for pairwise comparisons and Kruskal-Wallis tests for multi-group comparisons. Median relative abundance and prevalence were reported for pairwise comparisons. Benjamini-Hochberg correction was applied across taxa within each comparison, and FDR < 0.05 was considered statistically significant.

### Ethical Consideration

Approval for this study was obtained from the Ahanta West Municipal Health Directorate. Ethical clearance was given by the Committee on Human Research, Publication and Ethics at the KNUST School of Medicine and the Komfo Anokye Teaching Hospital, Kumasi. Approval number for the ethical clearance was CHRPE/AP/190/22. Written informed consent and assent were obtained from participants and guardians before data collection began and the study was conducted in accordance with the Declaration of Helsinki.

## Results

### Participant characteristics

The characteristics of the 76 participants included in the primary microbiome analysis are summarized in Table 1. No statistically significant differences were detected in measured demographic, anthropometric or medical-history variables between the study groups. The parasite-positive group included 39 children with helminth-only infection, two with flagellate-only infection and two with helminth-flagellate co-infection. The six external healthy controls were included in exploratory population comparisons.

**Table 1:** Characteristics of the primary microbiome cohort by intestinal parasite status.

| **Characteristic** | **Overall (n=76)** | **IP-negative (n=33)** | **IP-positive (n=43)** | **P-value** |
|---|---|---|---|---|
| **Age, years, median (IQR)** | 12.0 (10.0 to 14.0) | 12.0 (10.0 to 14.0) | 11.0 (10.0 to 14.0) | 0.95 |
| **Sex, n (%)** |  |  |  | 0.17 |
| Female | 40 (52.6) | 14 (42.4) | 26 (60.5) |  |
| Male | 36 (47.4) | 19 (57.6) | 17 (39.5) |  |
| **BMI-for-age Z-score, median (IQR)** | -1.0 (-1.8 to -0.4) | -1.0 (-1.9 to -0.6) | -1.1 (-1.8 to -0.4) | 0.78 |
| **Thinness, n (%)** |  |  |  | 1 |
| Yes, including severe thinness | 12 (15.8) | 5 (15.2) | 7 (16.3) |  |
| No | 64 (84.2) | 28 (84.8) | 36 (83.7) |  |
| **Height-for-age Z-score, median (IQR)** | -1.7 (-2.5 to -0.8) | -1.7 (-2.5 to -0.9) | -1.6 (-2.5 to -0.7) | 0.85 |
| **Stunting, n (%)** |  |  |  | 0.82 |
| Yes, moderate or severe | 31 (40.8) | 14 (42.4) | 17 (39.5) |  |
| No | 45 (59.2) | 19 (57.6) | 26 (60.5) |  |
| **Deworming status, n (%)** |  |  |  | 1 |
| Yes | 53 (69.7) | 23 (69.7) | 30 (69.8) |  |
| No | 23 (30.3) | 10 (30.3) | 13 (30.2) |  |
| **Antibiotic use, n (%)** |  |  |  | 0.32 |
| Yes | 10 (13.2) | 6 (18.2) | 4 (9.3) |  |
| No | 66 (86.8) | 27 (81.8) | 39 (90.7) |  |

IQR-Interquartile range

### Overall taxonomic composition

A total of 8,149,777 reads were obtained across 82 biological samples, with a median of 90,906 reads per sample. After quality filtering and chimera removal using DADA2, a total of 2,781 unique ASVs were retained for downstream microbiome analysis. In the study participants, the gut microbial communities were dominated by the Bacteroidota and Bacillota, which together accounted for most of the microbial community. Pseudomonadota was the next most abundant phylum. Spirochaetota, Cyanobacteriota, Verrucomicrobiota, Methanobacteriota, Campylobacterota and Thermodesulfobacteriota, occurred at substantially lower relative abundances. At genus level, *Segatella* was the most abundant genus. *Faecalibacterium*, *Blautia*, *Streptococcus*, *Escherichia*-*Shigella*, *Agathobacter*, *Ruminococcus*, *Leyella* and *Treponema* were also commonly detected.

### Gut microbiota according to parasite status

Bacteroidota was more abundant in parasite-positive participants (45.83%) than parasite-negative participants (41.74%), whereas Bacillota was lower in the positive group (43.23%) than in the negative group (45.94%). Pseudomonadota accounted for 6.57% and 8.37% in parasite-positive and parasite-negative participants, respectively (Fig 1).

**Fig 1.**
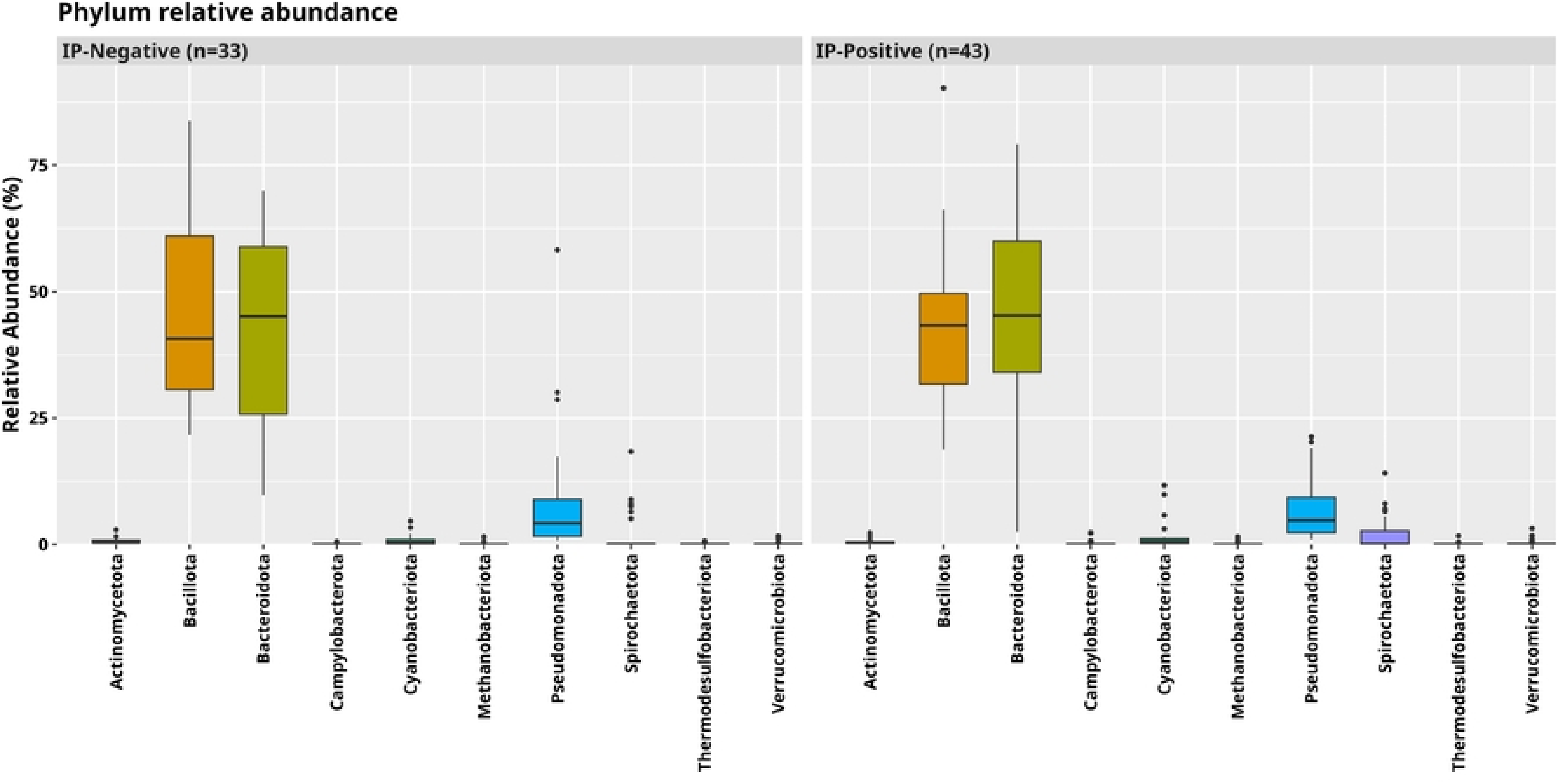
Phylum relative abundance by intestinal parasite (IP) status. Boxes represent the interquartile range, center lines indicate medians, whiskers extend to the most extreme values within 1.5 times the interquartile range, and points denote values beyond the whiskers.

*Segatella* was the most abundant genus in both groups, accounting for 36.14% in parasite-positive and 31.64% in parasite-negative participants. Other commonly detected genera included *Faecalibacterium*, *Blautia*, *Streptococcus*, *Escherichia*-*Shigella*, *Agathobacter*, *Ruminococcus*, *Leyella* and *Treponema* (Fig 2). No genus or phylum was significantly differentially abundant between the two groups after Benjamini-Hochberg false-discovery-rate correction. Differential abundance results at the genus and phylum levels are provided in S4 Table and S5 Table, respectively.

**Fig 2.**
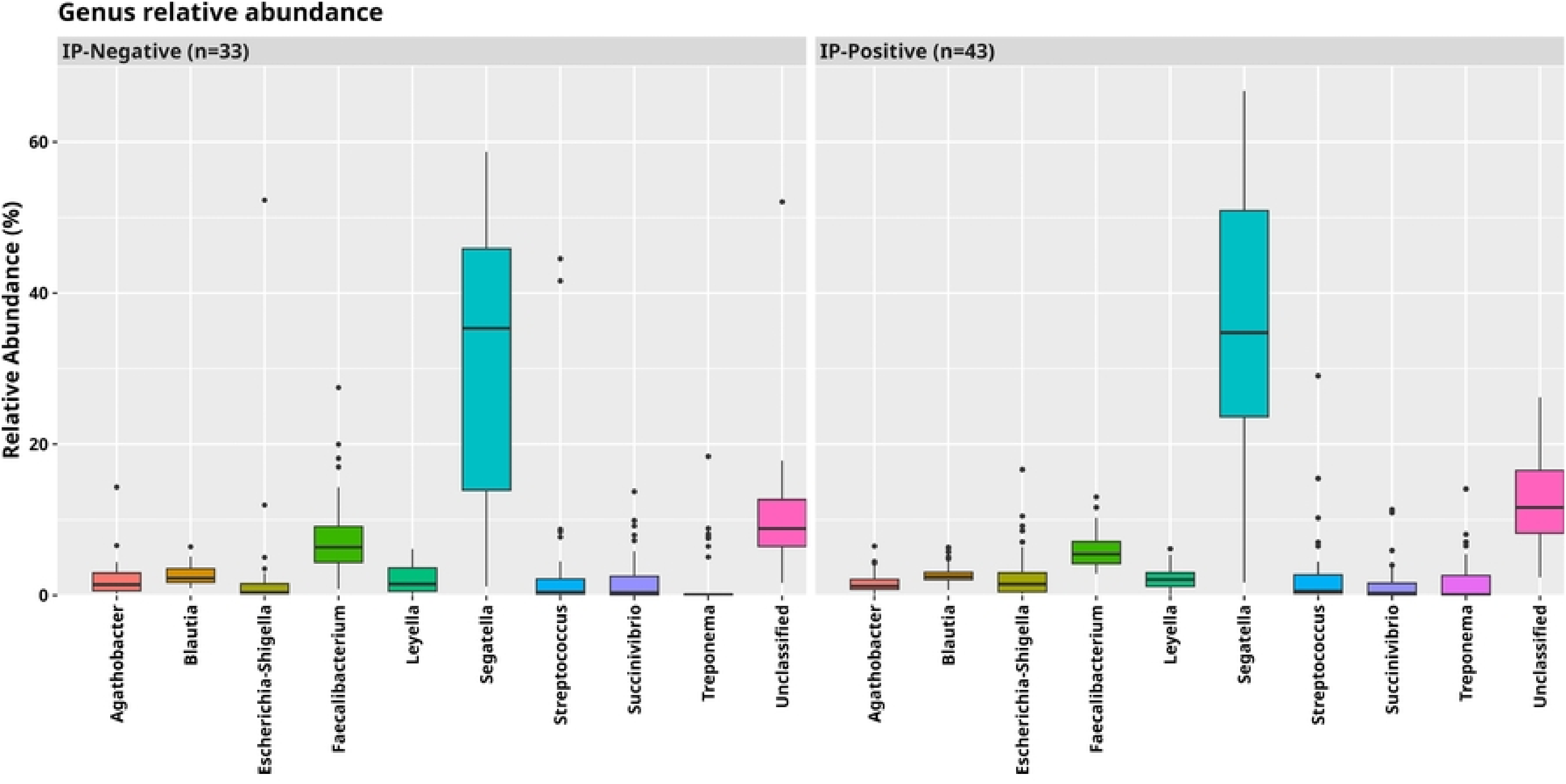
Genus relative abundance by intestinal parasite (IP) status. Boxes represent the interquartile range, center lines indicate medians, whiskers extend to the most extreme values within 1.5 times the interquartile range, and points denote values beyond the whiskers.

Alpha diversity did not differ significantly between parasite-positive and parasite-negative participants. Observed richness had a median of 353 ASVs in the positive group and 309 ASVs in the negative group (Mann-Whitney p = 0.2851). Shannon diversity (p = 0.4696), Inverse Simpson diversity (p = 0.3787) and Pielou Evenness (p = 0.5159) were also not significantly different. The distributions overlapped substantially (Fig 3). Sample-level alpha diversity values are provided in S1 Table, and summary statistics by group are shown in S2 Table.

**Fig 3.**
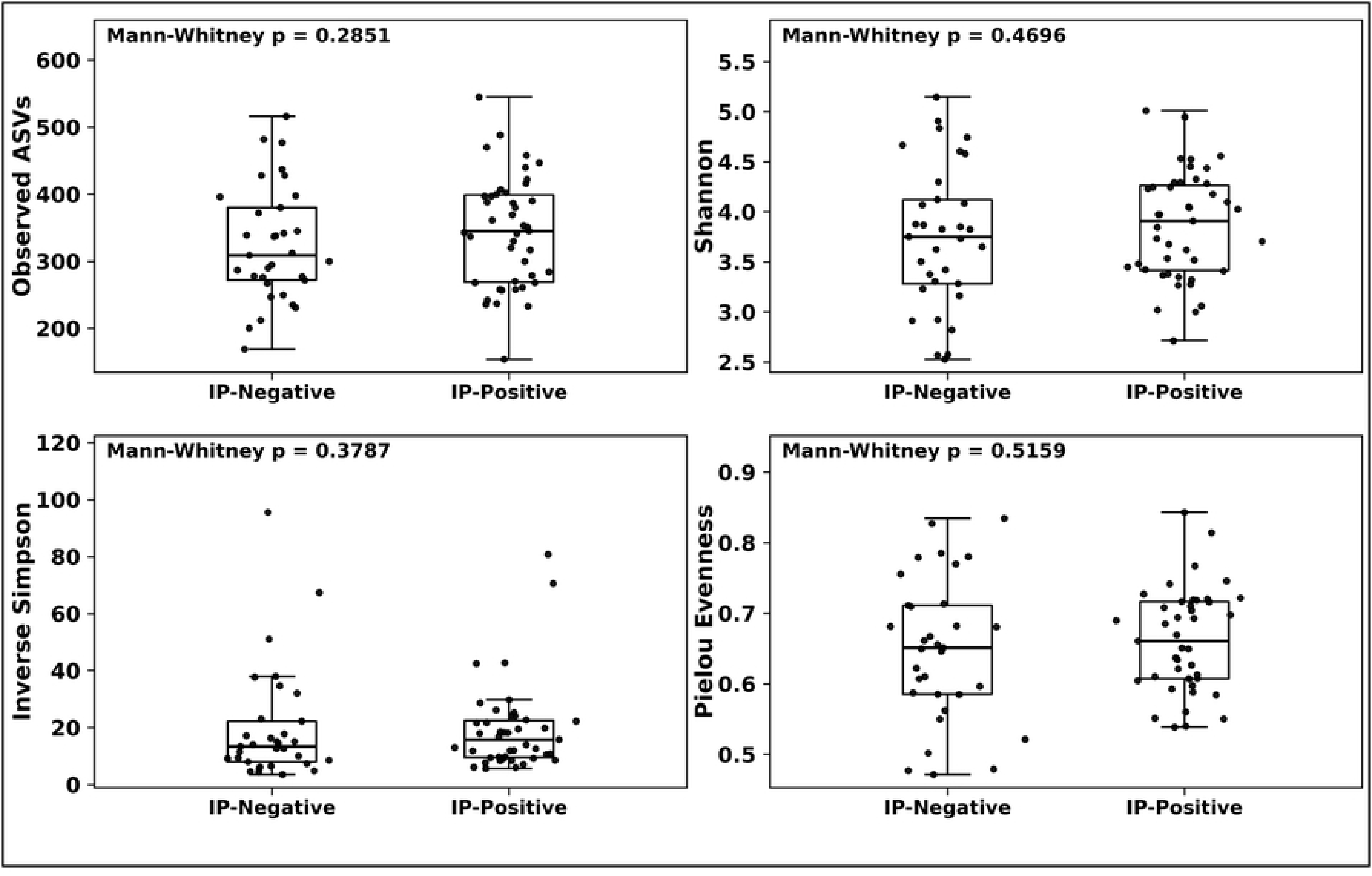
Alpha diversity by intestinal parasite (IP) status. Each dot represents an individual sample.

PERMANOVA detected no significant overall difference in beta diversity between parasite-positive and parasite-negative participants using Bray-Curtis (p = 0.0665), weighted UniFrac (p = 0.1651) or unweighted UniFrac (p = 0.1921). PCoA ordinations showed substantial overlap between the two groups (Fig 4). However, the dispersion differences remained significant after false-discovery-rate correction for Bray-Curtis (FDR = 0.039) and weighted UniFrac (FDR = 0.0327). The unweighted UniFrac PERMDISP result was not significant (FDR = 0.8776). These dispersion differences should therefore be distinguished from the non-significant PERMANOVA centroid comparisons. Full PERMANOVA and PERMDISP statistics for all distance metrics and group comparisons are reported in S3 Table.

**Fig 4.**
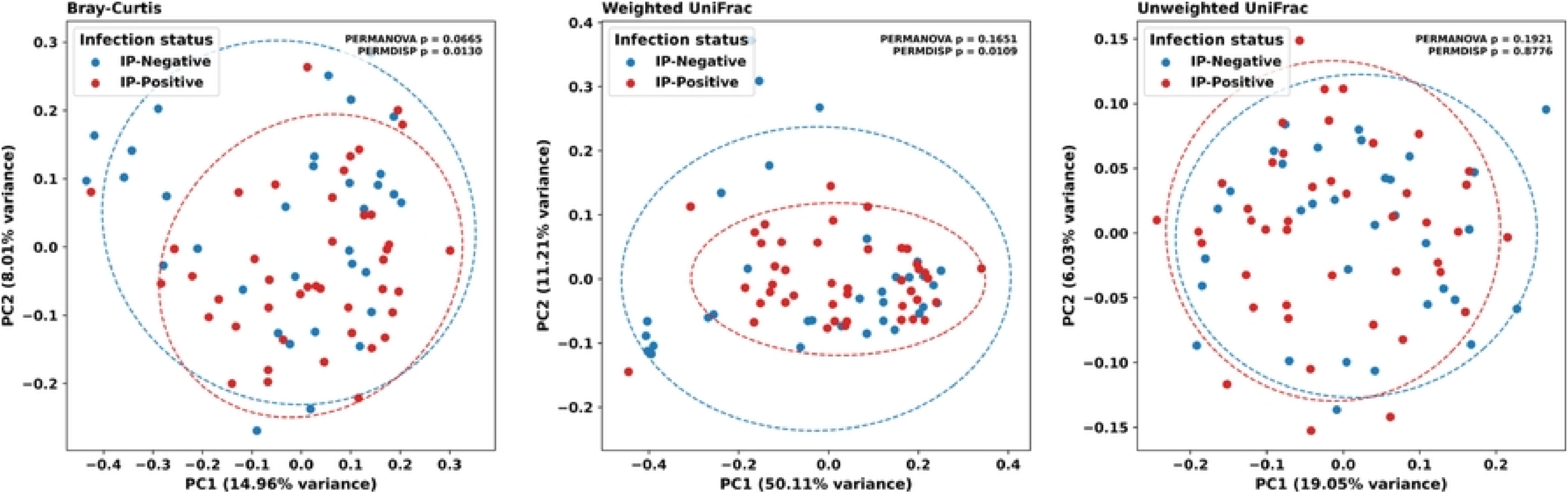
Beta diversity by intestinal parasite (IP) status. Principal coordinates analysis (PCoA) of Bray-Curtis, weighted UniFrac, and unweighted UniFrac distances for IP-negative and IP-positive samples. Each point represents a sample; dashed ellipses summarize within-group spread.

### Influence of participant characteristics on gut microbiota

In the 76-participant cohort, alpha diversity was not associated with sex, deworming status, or antibiotic use after correction for multiple testing. Sex comparisons showed nominal differences in Pielou evenness in the raw and rarefied analyses (p = 0.0334 and p = 0.0325, respectively) and in raw Shannon diversity (p = 0.0475). However, none remained significant after correction. Among the 43 parasite-positive participants, alpha diversity was not associated with age, sex, deworming, antibiotic use, or nutritional status. Beta diversity results stratified by participant characteristics are shown in S6 Table (antibiotic use), S7 Table (deworming status), and S8 Table (gender).

Marginal PERMANOVA models in the full cohort, with IP status included as a covariate, found no significant association between beta diversity and sex, deworming, antibiotic use, age, BMI-for-age Z-score, or height-for-age Z-score across Bray-Curtis, weighted UniFrac, and unweighted UniFrac distances after BH correction across 18 tests (minimum q = 0.414; Fig 5). In the separate analysis restricted to parasite-positive participants, age had a nominal association with Bray-Curtis composition (p = 0.0431), but not with weighted or unweighted UniFrac. Pairwise age comparisons did not remain significant after correction.

**Fig 5.**
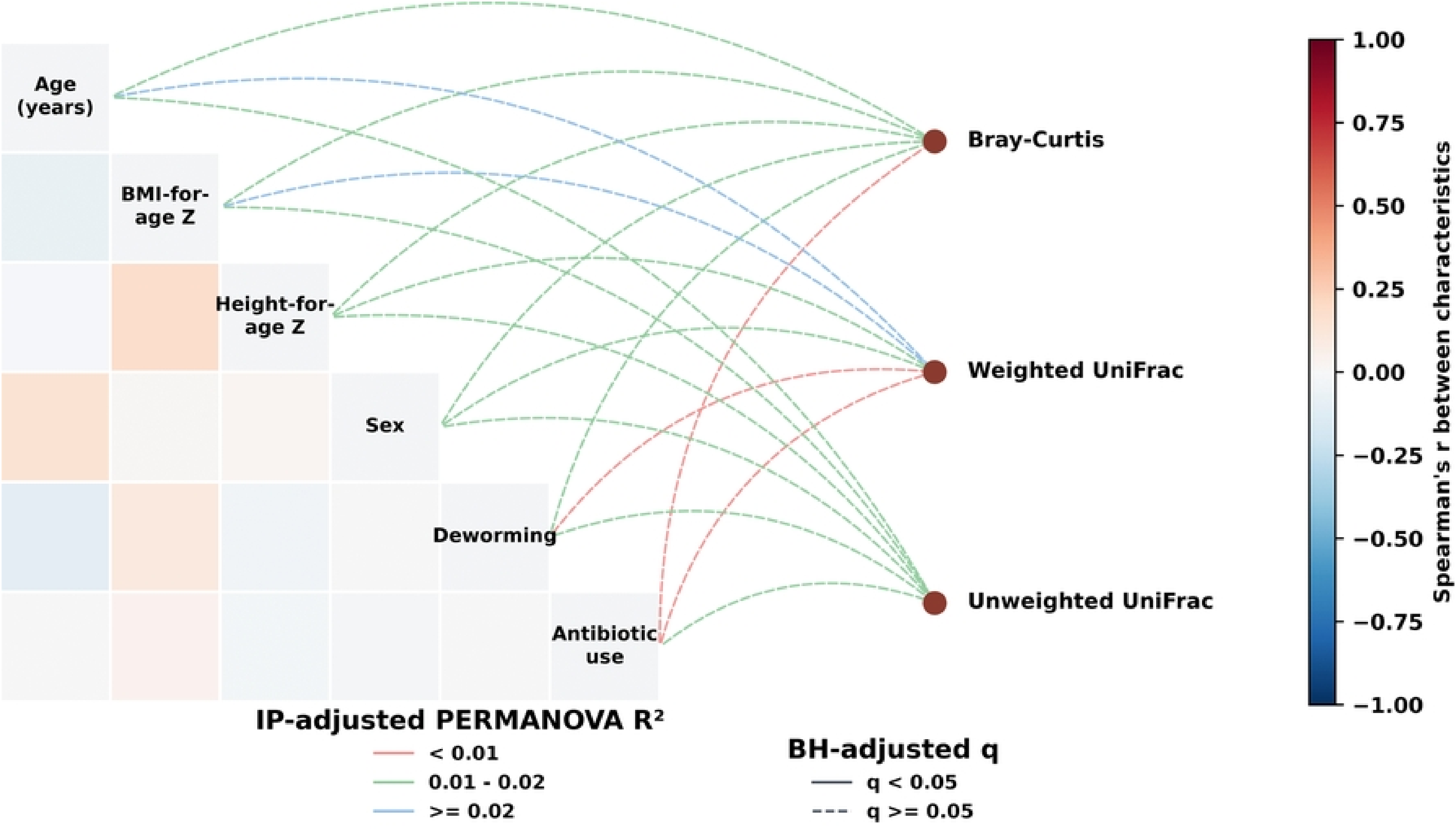
Participant characteristics and gut microbiota beta diversity. Links show marginal PERMANOVA results for 76 participants, with IP status included as a covariate.

At the phylum level, Cyanobacteriota showed a sex-associated signal in the within-comparison analysis (FDR = 0.038), but this did not remain significant after broader correction across characteristics and taxonomic ranks (q = 0.591). No phylum or genus association with deworming status or antibiotic use remained significant after broader correction.

### Gut microbiota according to Ascaris infection intensity

Among the 41 children with helminth infection, 11 (26.83%) had very-low intensity (+), 17 (41.46%) had low intensity (++), eight (19.51%) had moderate intensity (+++) and five (12.20%) had high intensity (++++).

Bacteroidota accounted for 48.58%, 44.82%, 38.66% and 49.76% of the microbial community in the very-low, low, moderate and high-intensity groups, respectively. Bacillota accounted for 42.36%, 42.54%, 50.54% and 40.79%, respectively. Pseudomonadota accounted for approximately 4-9% across the groups (Fig 6).

**Fig 6.**
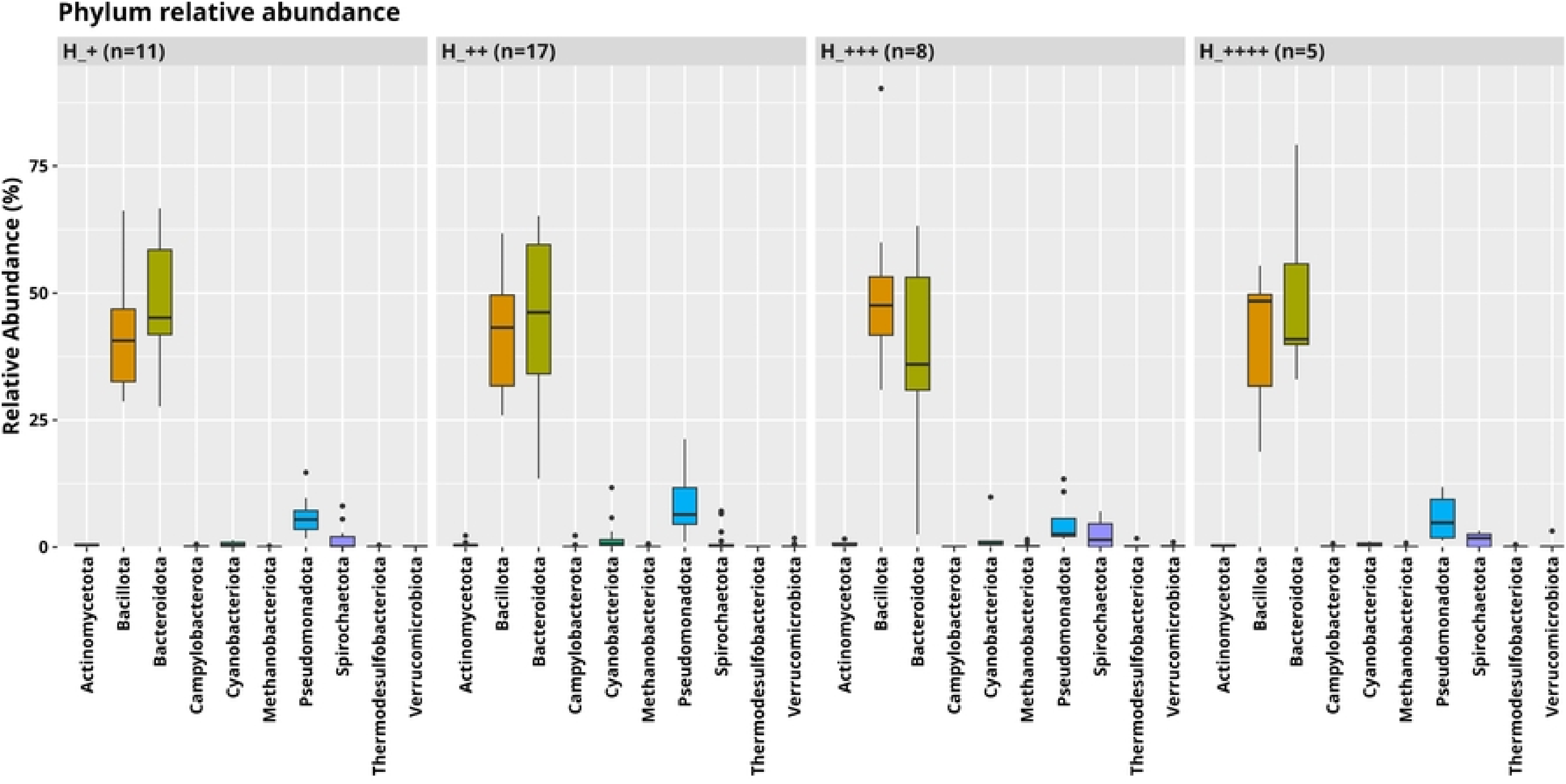
Phylum relative abundance by helminth intensity. Boxes represent the interquartile range, center lines indicate medians, whiskers extend to the most extreme values within 1.5 times the interquartile range, and points denote values beyond the whiskers.

At genus level, *Segatella* remained the most abundant genus across all intensity categories, accounting for 37.55%, 35.83%, 30.71% and 40.05% in the very-low, low, moderate and high-intensity groups, respectively. *Faecalibacterium*, *Blautia*, *Streptococcus*, *Agathobacter* and *Escherichia-Shigella* were also detected across all groups, with modest descriptive variation (Fig 7). No phylum or genus was significantly differentially abundant across intensity groups after false-discovery-rate correction.

**Fig 7.**
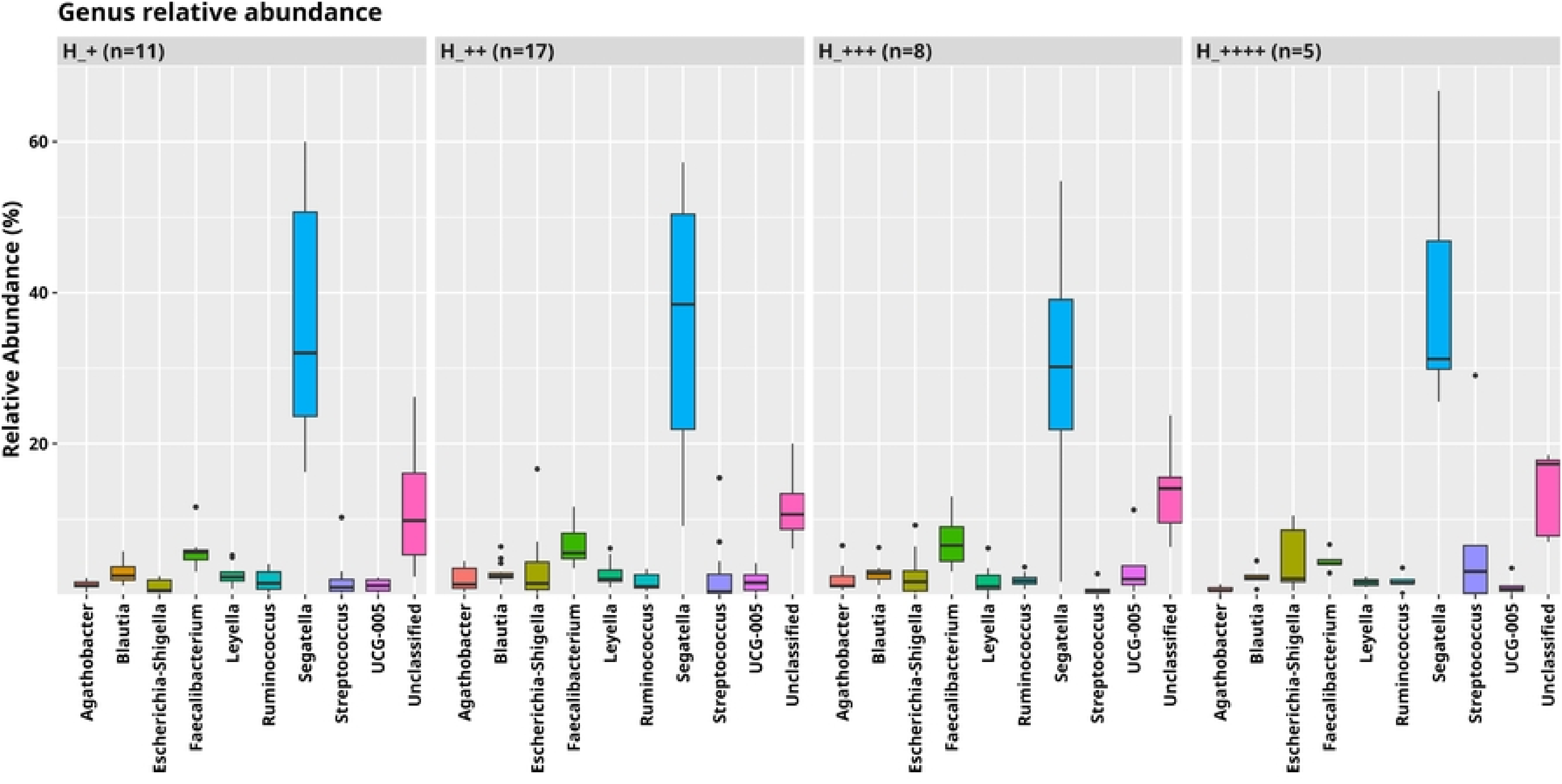
Genus relative abundance by helminth intensity. Boxes represent the interquartile range, center lines indicate medians, whiskers extend to the most extreme values within 1.5 times the interquartile range, and points denote values beyond the whiskers.

Alpha diversity did not differ significantly across the four intensity groups. Observed ASVs and Chao1 (Kruskal-Wallis p = 0.4374 and 0.4374), Shannon diversity (p = 0.4723), Simpson dominance and Gini-Simpson diversity (p = 0.6696) and Pielou evenness (p = 0.5667) were not significant. PERMANOVA showed no significant overall community-composition difference across intensity groups using Bray-Curtis (p = 0.4177), weighted UniFrac (p = 0.4695) or unweighted UniFrac (p = 0.1262). The distributions overlapped substantially. PERMDISP found no overall dispersion difference for Bray–Curtis (p = 0.3987) or weighted UniFrac (p = 0.7523). Unweighted UniFrac indicated unequal dispersion across intensity groups (unadjusted p = 0.0158; BH-adjusted q = 0.0474 across the three overall distance tests). Pairwise FDR-adjusted unweighted UniFrac PERMDISP tests were significant for H+ versus H+++ (q = 0.0428), H++ versus H+++ (q = 0.0354), and H+++ versus H++++ (q = 0.0428). Beta diversity statistics stratified by helminth infection intensity are provided in S9 Table.

### Parasite subtypes

Two children had flagellate-only infection and two had helminth-flagellate co-infection. Because these subgroups were small, no formal statistical interpretation is made for subtype-specific differences.

### External healthy controls

In the healthy controls, mean relative abundance was highest for Bacillota (65.98%), followed by Bacteroidota (18.18%) and Actinomycetota (12.23%). PERMANOVA indicated that overall community composition differed between controls and both study groups using Bray-Curtis (both p = 0.0001), weighted UniFrac (IP-negative p = 0.0004; IP-positive p = 0.0001), and unweighted UniFrac (both p = 0.0001; all adjusted q ≤ 0.0006). PERMDISP was not significant for these comparisons after correction (all q ≥ 0.292), providing no evidence that the PERMANOVA findings were driven by unequal within-group dispersion (Fig 8).

**Fig 8.**
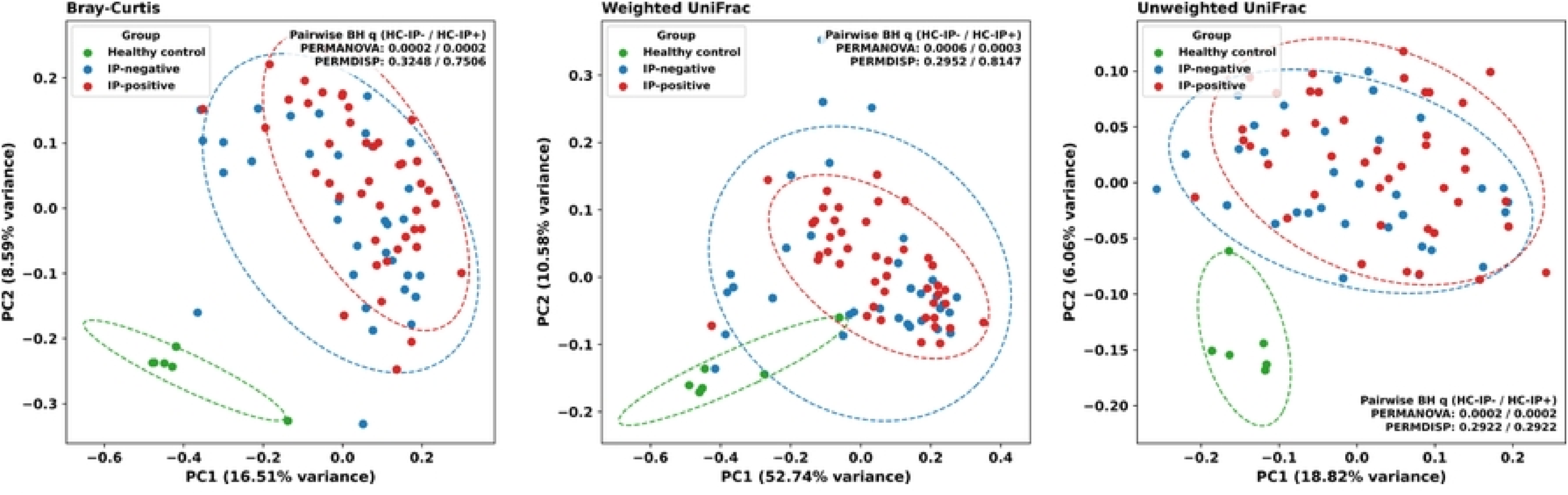
Beta diversity by intestinal parasite (IP) status and external healthy controls. Each point represents a sample; dashed ellipses summarize within-group spread. Pairwise Benjamini-Hochberg-adjusted q-values for PERMANOVA and PERMDISP are shown for healthy controls versus IP-negative and IP-positive groups, in that order.

Differential-abundance analyses identified FDR-significant phylum-level differences between controls and each study group. At genus level, *Faecalibacterium* and *Blautia* were more abundant in controls than in either group: median *Faecalibacterium* abundance was 20.27% in controls, 7.43% in IP-negative participants, and 6.04% in IP-positive participants; median *Blautia* abundance was 8.18%, 2.47%, and 2.73%, respectively. Both genera differed significantly in each comparison after FDR correction (Fig 9).

**Fig 9.**
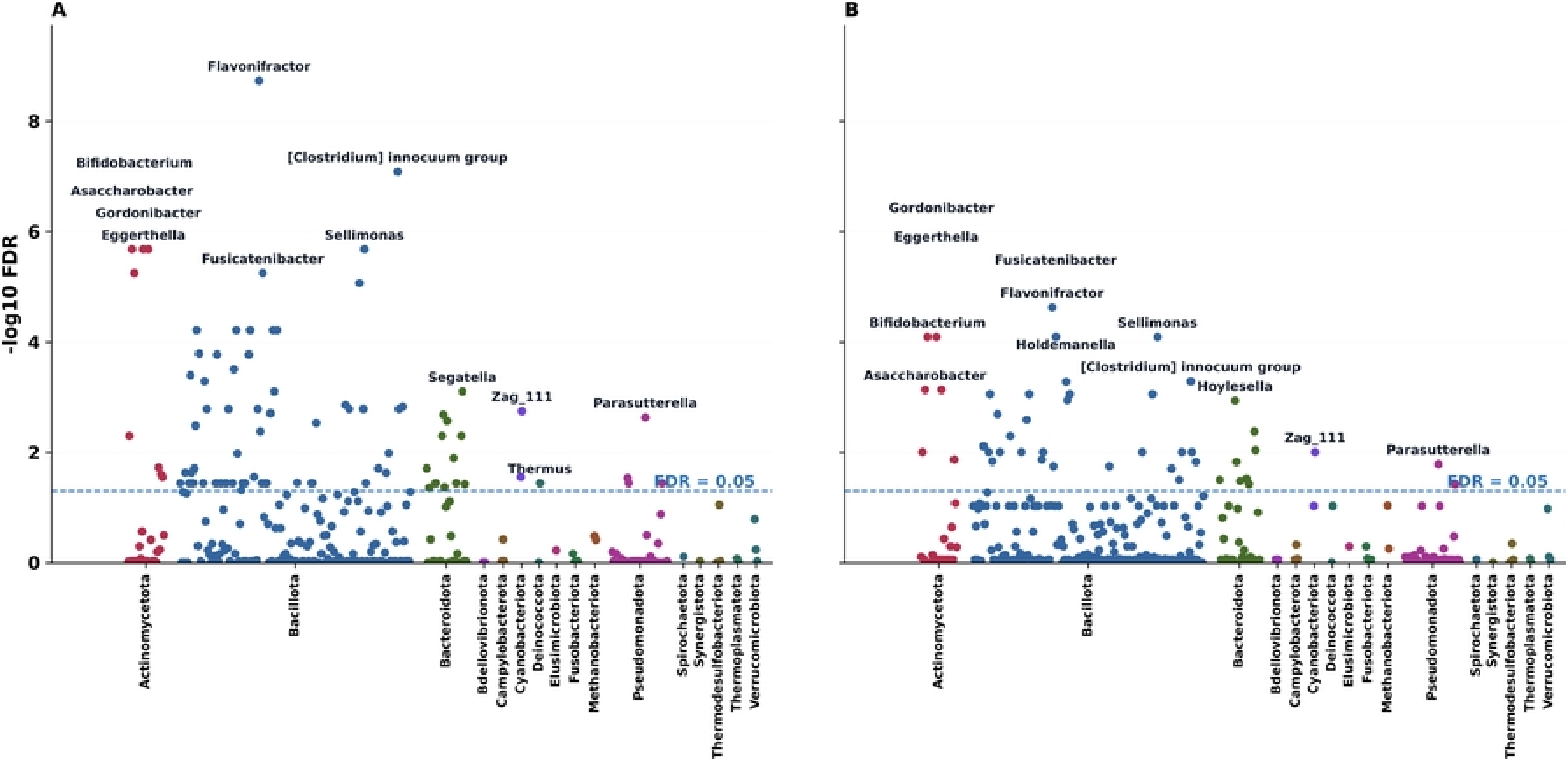
Genus-level differential abundance between healthy controls and IP-positive (A) and IP-negative (B) participants. Points are grouped by phylum; colors distinguish phyla, and the dashed line marks FDR = 0.05.

## Discussion

In this cohort, intestinal parasitic infection was not accompanied by a pronounced change in gut microbiota structure, adding to evidence that such effects are not uniform across populations. The gut microbiota structure reflected a broadly conserved microbial profile. This broad phylum-level pattern is consistent with previous paediatric studies, although the relative abundances vary across populations and with age and diet [2,9,22]. The presence of Faecalibacterium and Blautia, further reflects features commonly reported in paediatric gut microbiome studies. The similarity in the dominant microbial profiles between parasite-positive and parasite-negative children may be considered as evidence aligning with the growing recognition that the human gut microbiome possesses a considerable ecological resilience that enables it to maintain its core taxonomic structure despite biological disturbances [1,23].

The absence of significant differences between the parasite positive and negative participants is consistent with findings reported by Klomkliew et al. [24], who observed that Ascaris lumbricoides infection was associated with variations in the relative abundance of some bacterial taxa without significant differences in the overall microbial community profiles. This suggests that such effects may be specific to some taxa rather than consistent across the whole community and may not necessarily result in substantial restructuring of the gut bacterial community. The distinct microbiome profile observed among the external healthy controls further highlights the potential influence of geographical, dietary and environment factors on the microbial composition.

The gut microbiota of the study’s participants was dominated by the phyla Bacteroidota and Bacillota, with Segatella being the most abundant genus. Although the predominance of Segatella is an important feature of the microbial profile of this cohort, it cannot be directly attributed to dietary patterns because dietary intake was not assessed in this study. Nevertheless, previous studies provide the context for understanding the potential relevance of this genus. De Filippo et al. [25], in a comparative study of children living in rural and urban settings in Burkina Faso and Italy, reported a greater representation of fibre associated genera, including Prevotella, among children from the rural setting, whose diets were characterised by cereals, legumes, and vegetables. Similarly, Panwar et al. [26] demonstrated that Segatella possesses polysaccharide-utilisation systems that enable the breakdown of several plant-derived polysaccharides. These findings highlight the potential the potential association between Segatella and the utilization of dietary plant polysaccharides, although they do not establish that dietary fibre intake, typical of rural Ghana settings like Ahanta West, accounted for its predominance in this study. In comparison, the external controls from the Oforikrom Municipality showed a descriptively higher relative abundance of Bacillota and Actinomycetota, with genera Blautia, Faecalibacterium and Agathobacter also presented in their microbial profiles. Although of these taxa have been associated with modern westernised foods, which frequently consumed in urban settings [1,22,27], this study does not establish that westernised dietary intake accounted for this microbial profile in the Oforikrom samples.

Host characteristics, including sex, age, nutritional status, deworming history and antibiotic use, were not significantly associated with overall microbial community structure. Although some descriptive variations in the bacterial abundance were observed according to those characteristics, they did not translate into statistically significant differences in the community composition. These findings suggest that the measured host characteristics contributed relatively little to the observed microbial variation within this study population. Nevertheless, unmeasured factors such as dietary patterns, sanitation, socioeconomic conditions and environmental exposure may have contributed to the individual differences in the gut microbiota [1].

The examination of Ascaris spp. infection intensity also revealed no significant association with microbial richness, diversity or overall community composition. Although variations in the relative abundance of Bacteroidota, Bacillota and Segatella were observed across infection intensity categories, the dominant microbial profile remained broadly conserved. This finding is consistent with observations of Klomkliew et al. [24], who found that although Ascaris lumbricoides infection was associated with slight changes in relative abundances of some bacterial communities of the host gut microbiota, the overall gut bacterial profiles of the human host did not differ significantly according to infection intensity. Their findings therefore provide a useful point of comparison for this study, suggesting that the relationship between *Ascaris* burden and the host gut microbiota may not necessarily follow an intensity-dependent pattern.

These observed compositional changes may be as a result of changes in nutrient availability, intestinal mucus production and host immune regulations that accompanies increasing parasite loads. Helminths are known to influence mucosal immune responses through mechanisms that promote regulatory and Type 2 immune pathways, which may indirectly shape the ecological niches available to resident microorganism [3,28]. Such mechanisms may shape available ecological niches for resident microorganisms, but the maintenance of a broadly conserved core microbiome suggests these represent gradual abundance shifts rather than evidence of widespread microbial dysbiosis.

The predominance of low-intensity infections and the relatively small number of high-intensity infections in this population also offers a possible explanation for this observation. However, the absence of significant differences in the gut microbiota of the participants across the various intensity groups does not prove that parasite burden or infection intensity has no influence on the structure of the host gut microbiome. Rather, this study indicates that no clear whole-population impact of Ascaris burden could be detected, with respect to microbial richness, diversity or composition, within the infection intensity range represented in the collected sample. It also suggests that, in the face of a predominantly low-intensity Ascaris spp. exposure, the gut maintained a broad ecological stability, with only subtle effects at individual taxa.

Owing to the limited number of flagellate-infected and co-infected children in this study, definite interpretation could not be made from their findings, although these participants have a similar microbiota structure as those with the *Ascaris* spp. infection. However, previous studies have suggested that co-infections involving multiple intestinal parasites may generate a more complex host immune response and gut microbial alterations than single-species infection, although evidence remains inconsistent, influenced by the parasite combinations, infection intensity and host characteristics [29,30].

These findings suggest that the gut microbiota of school-aged children possesses considerable ecological resilience, enabling it to accommodate increasing parasite burden through redistribution of abundance of resident taxa rather than through extensive loss or replacement of microbial diversity. Parasites and bacteria share the intestinal environment and interact through multiple mechanisms, including nutrient competition, modification of the mucus and modification of host immune system. Such interactions may not necessarily lead to loss of diversity or restructuring of the microbiota composition. Instead, the microbial community may remain broadly intact while the abundance of individual taxa gradually changes [21,31]. This possibility is consistent with the taxonomic findings of this study, in which a core taxonomic structure was maintained across different infection conditions, with certain genera consistently dominating regardless of infection status or intensity.

## Conclusion

This study found that IPIs were not associated with significant differences in the gut microbial richness, diversity and overall community structure among school-age children in rural Ghana. Similarly, increasing Ascaris spp. infection intensity did not correspond to significant changes in microbial diversity or community composition. Despite some variations in the relative abundance of individual bacterial taxa, the gut microbiota remained broadly conserved, with *Bacteroidota* and *Bacillota* as the predominant phyla and *Segatella* as the dominant genus. The findings suggest that IPIs do not necessarily result in substantial alterations in the gut microbiota community within the infection conditions examined.

## Limitations of the study and recommendations

This study was limited by the relatively small microbiome sample size, particularly within the infection-intensity subgroups, which may have reduced the ability to detect subtle microbial differences. The cross-sectional study design also limited the assessment of temporal relationships between IPIs and the gut microbiota composition. Furthermore, parasite detection relied on microscopy, which may have limited sensitivity, while the microbiome analysis was based on 16S rRNA sequencing and therefore provided information primarily on bacterial taxonomic composition rather than microbial functional capacity. The study also lacked detailed assessment of potentially important determinants of gut microbiota composition, particularly, diet intake, sanitation practices, socioeconomic status and environmental exposures. As such, these limitations should be considered when interpreting observed associations and generalizing the findings of this study to other populations.

Future studies should involve larger, longitudinal cohorts with adequate representation of different parasite species and infection intensities and coinfections. Advanced approaches, including metagenomic and metabolomic analysis, as well as more sensitive parasitic diagnostic techniques could also be considered where funding and laboratory capacity permit. Further investigations should also incorporate dietary, environmental and socioeconomic factors to provide a more comprehensive understanding of parasite-microbiota interactions among children in Ghana.

## Data Availability

The data underlying the findings are within the manuscript and its Supporting Information files.

## Acknowledgements

The authors acknowledge the microbiota vault for their services provided.

## Supporting Information Captions

S1 Table. Alpha diversity per sample. Observed ASVs, Chao1, Shannon, Simpson Dominance, Gini-Simpson, Inverse Simpson, Pielou Evenness, and total reads for all 86 samples.

S2 Table. Alpha diversity statistics. Kruskal-Wallis test results comparing alpha diversity metrics across groups.

S3 Table. Beta diversity statistics. PERMANOVA and PERMDISP results for Bray-Curtis, weighted UniFrac, and unweighted UniFrac across all groups.

S4 Table. Differential genus abundance. Median relative abundance, prevalence, log2 fold change, p-value, and FDR for genera differentially abundant between groups.

S5 Table. Differential phylum abundance. Median relative abundance, prevalence, log2 fold change, p-value, and FDR for phyla differentially abundant between groups.

S6 Table. Beta diversity statistics by antibiotic use. PERMANOVA and PERMDISP results comparing antibiotic users vs non-users.

S7 Table. Beta diversity statistics by deworming status. PERMANOVA and PERMDISP results comparing dewormed vs non-dewormed participants.

S8 Table. Beta diversity statistics by gender. PERMANOVA and PERMDISP results comparing female vs male participants.

S9 Table. Beta diversity statistics by helminth intensity. PERMANOVA and PERMDISP results across helminth infection intensity categories.

